# Development of a Japanese version of the Dementia Public Stigma Scale (DePSS-J)

**DOI:** 10.64898/2026.12.03.26369568

**Authors:** Taiji Noguchi, Yuta Kubo, Kyosuke Yorozuya, Takahiro Hayashi, Erhua Shang

**Affiliations:** Department of Community Health and Preventive Medicine, Hamamatsu University School of Medicine, Hamamatsu, Japan; Department of Socio-Information Studies, Shizuoka University, Hamamatsu, Japan; Faculty of Health Sciences, Bukkyo University, Kyoto, Japan; Faculty of Rehabilitation Sciences, Aichi Medical College, Kiyosu, Japan; Faculty of Human Health, Aichi Toho University, Nagoya, Japan

**Author notes:** Corresponding author: Taiji Noguchi, PhD, Department of Community Health and Preventive Medicine, Hamamatsu University School of Medicine 1-20-1, Handayama, Chuoku, Hamamatsu, Shizuoka 431-3192, Japan.

**Keywords:** Attribution theory, Stigma, Discrimination, Stereotype, Prejudice

## Abstract

**Background:** There are no well-established scales to evaluate the dementia-related public stigma based on stigma theory. This study aimed to develop a Japanese version of the Dementia Public Stigma Scale (DePPS-J), which was based on attribution theory.

**Methods:** This study involved 319 community-dwelling middle-aged and older adults without self-reported dementia (mean age = 76.3 years; 80.3% women), who completed a mailed questionnaire in Aichi Prefecture in Japan. Of them, 70 individuals also completed the one-month retest survey. Participants completed the DePSS-J, a 16-item instrument originally developed in Australia, which consists of five factors across three dimensions of dementia-related stereotypes, prejudice, and discrimination based on attributable theory, with forward and back translations.

**Results:** Confirmatory factor analysis showed that all items loaded on their hypothesized five factors, with standardized loadings ranging from 0.410 to 0.955, and the model showed marginal to acceptable fit. Most subscales and the overall showed acceptable to good internal consistency (Cronbach’s alpha = 0.72 to 0.86; McDonald’s omega = 0.72 to 0.86; Spearman-Brown = 0.56 to 0.84 for two-item subscales) and moderate to good test-retest reliability (intraclass correlation coefficients = 0.55 to 0.79). DePSS-J correlated moderately with other measures of dementia-related public stigma (r = 0.314 to 0.554), while it correlated weakly with mental health indicators (r = -0.181 to -0.050 for subjective well-being; 0.102 to 0.181 for psychological distress).

**Conclusions:** The study provides a theory-based measure of dementia-related public stigma, thereby helping to deepen understanding and reduce it in Japanese society.

## Introduction

Dementia, a degenerative neurological disorder characterized by cognitive decline, is one of the greatest gerontological and public health challenges. The estimated number of people living with dementia globally was 57.4 million in 2019, projected to affect 152.8 million by 2050 (GBD. 2019 Dementia Forecasting Collaborators, 2022). Japan, a fast-aging country, has one of the highest rates of dementia. Approximately 4.72 million Japanese older adults were living with dementia in 2025 (Kyushu University, 2023; Tajika et al., 2026), leading to estimates that one-third of this population will be affected by dementia or mild cognitive impairment by 2060 (Nakahori et al., 2021). In response to this increase in the number of people living with dementia, Japan launched the Basic Act on Dementia to Promote an Inclusive Society in 2023, highlighting the development of a dementia-friendly society that ensures people living with dementia and their families live in the community with dignity (Ministry of Health, Labour and Welfare, 2024).

Despite the high prevalence, dementia-related stigma is common, representing a potential barrier to care and support for people living with dementia (Alzheimer’s Disease International, 2024; The Lancet Neurology, 2024). Stigma is a complex social phenomenon where a socially marked group difference is identified and devalued, and used as a cause of discrimination against individuals or groups (Corrigan & Watson, 2002). It is often classified into public and self-stigma. Public stigma can be defined as a negative reaction toward a stigmatized group from large social groups, while self-stigma is when people with a stigmatized condition internalize the negative beliefs and attitudes they perceive from society (Alzheimer’s Disease International, 2024; Corrigan & Watson, 2002; Nguyen & Li, 2020; Werner & Heinik, 2008). Dementia-related public stigma not only leads to negative treatment and discrimination toward people living with dementia, but can also contribute to feelings of shame and humiliation in those living with dementia (Kohl et al., 2025; Nguyen & Li, 2020). Furthermore, dementia-related stigma may cause their loss of social interaction, exclusion from decision-making, delayed or withheld disclosure of diagnosis, and limited access to appropriate medical and care (Benbow & Jolley, 2012; Brigiano et al., 2025). Hence, appropriately capturing public stigma toward dementia and developing strategies for its reduction have important implications.

Attribution theory is a useful framework for understanding the process of developing public stigma (Corrigan, 2000). This theory explains how people perceive the causes of stigmatized conditions and how those beliefs shape their emotional and behavioral responses toward individuals (Sheehan et al., 2022), describing the endorsement of negative beliefs and behaviors toward stigmatized groups by a large social group. The theory suggests that public stigma comprises three aspects: stereotypes (i.e., negative beliefs about stigmatized groups), prejudice (i.e., negative emotional reactions to stereotypes), and discrimination (i.e., behavioral consequences of prejudice) (Kolmans et al., 2026). Public stigma occurs when the majority of people in a community hold negative beliefs about people living with dementia (stereotypes), harbor negative feelings toward them due to these stereotypes (prejudice), and consequently treat them unfairly (discrimination). For instance, people living with dementia may be perceived as dangerous, they may elicit fear or anxiety in others, and they may be socially avoided.

Although several scales of dementia-related public stigma and related scales have been established in Japan, there is a lack of measures based on stigma theory. For instance, the Dementia Attitudes Scale measures people’s positive attitudes toward dementia, such as tolerance and friendliness (Kim & Kuroda, 2011). This helps assess general attitudes toward dementia, but it fails to capture complex aspects of public stigma. The Approaches to Dementia Questionnaire assesses person-centered attitudes toward people living with dementia (Suzuki et al., 2009); but it captures the attitudes in care settings and is not suitable for assessing stigma in the general population. The Phillipson Dementia Stigma Assessment Scale (PDSA; its Japanese version: PDSA-J) is a dementia-related public stigma scale (Noguchi et al., 2023; Noguchi et al., 2022; Phillipson et al., 2014). Its validity and reliability, including a short version, have been verified in Japan (Noguchi et al., 2023; Noguchi et al., 2022). The PDSA-J is characterized by its multidimensionality, which captures positive beliefs and attitudes about dementia, as well as negative aspects such as avoidant behavior and fear. However, the PDSA-J is not based on explicit stigma theory, which may not be sufficient to deeply understand people’s stigmatization processes. Thus, Japanese instruments that assess multiple components of public stigma, including stereotypical perceptions, emotional reactions, and exclusionary behavioral intentions within a coherent stigma framework, remain limited.

The Dementia Public Stigma Scale (DePSS) is an established instrument based on attribution theory (Kim et al., 2022). The DePSS was originally developed in Australia, with promising psychometric properties, and has since been rolled out internationally, including in Dutch (Kolmans et al., 2026), Italy (Sturaro et al., 2025), Chinese (Lu et al., 2026; Lu et al., 2023), and Korean (Choi & Jeongsoo, 2025). The DePSS consists of a five-factor structure and a 16-item construct that includes concepts of stereotypes (e.g., perception as incapable, non-recognition of personhood, and burden on society), prejudice (e.g., emotion of fear and discomfort), and discrimination (e.g., behavior of social exclusion) (Kim et al., 2022), which can be helpful in well understanding people’s complex stigmatizing processes. This may contribute to promoting a dementia-friendly society in Japan through developing strategies to reduce dementia-related stigma.

Accordingly, this study aimed to develop a Japanese version of the DePSS (DePSS-J) and examine its validity and reliability. We translated the DePSS into the Japanese language with a standard translation process and evaluated its suitability in a Japanese sample. Establishing this instrument would help to understand the public stigma against dementia and promote its reduction in Japanese society.

## Methods

### Study participants

This cross-sectional study used data from the third wave of the survey of community-dwelling middle-aged and older adults. Between July and August 2022, a questionnaire-based survey was conducted for middle-aged and older individuals from public facility visitors, such as community and cultural centers, in Aichi, located in central of Japan (wave 1). The questionnaire was distributed to a total of 1,000 individuals recruited conveniently at the venue, and 648 responses were collected by mail (response rate = 64.8%). After excluding 38 individuals who did not agree to participate in the study, a mailed follow-up survey was conducted between July and August 2026 (wave 3). Then, 359 individuals responded (follow-up rate = 58.8%). Among them, 21 respondents with missing data in the DePSS-J were excluded. Furthermore, 4 respondents with self-reported dementia and 15 respondents with missing data on the item were excluded. Thus, 319 participants were included in the final analysis.

Of the participants, a randomly selected subsample of one-fourth was asked to complete a retest in September 2026 with the same questionnaire format. The retest was to assess the stability of the measure over one month. Ultimately, 70 participants completed both surveys.

This study was reviewed and approved by the research ethics committee of Hamamatsu University School of Medicine (No. 26-047). All participants were informed that their involvement in the study was voluntary and that returning the questionnaire via mail with the acceptance checkbox marked served as an indication of their consent to participate. This study was conducted in accordance with the Declaration of Helsinki.

### Dementia Public Stigma Scale (DePSS)

We used the DePSS developed by Kim et al. in Australia to evaluate dementia-related public stigma (Kim et al., 2022). This instrument consists of five factors with 16 items that assess stereotypes, prejudice, and discrimination toward dementia, based on attribution theory (Corrigan, 2000; Sheehan et al., 2022). Stereotypes are measured with three factors: Incapability and loss (5 items; e.g., “People with dementia are incapable of making any personal decisions”); Acknowledgment of personhood (3 items; e.g., “It is possible to enjoy interacting with people with dementia”); and Burden (2 items; “People with dementia are a burden on the healthcare system”). Prejudice is measured with one factor: Fear and discomfort (4 items; e.g., “I am afraid of people with dementia”). Finally, discrimination is measured with one factor: Exclusion (2 items; e.g., “I would exclude people with dementia from activities”). Respondents are asked to indicate to what extent they agree with each item on a 7-point Likert scale. Response options range from 1 = strongly disagree to 7 = strongly agree, with six reversed items, which were reverse-coded prior to analysis. The total DePSS score is the sum of the 16 items (range 16 to 112), with higher scores indicating more stigmatizing.

The translation of the DePSS into Japanese was informed by relevant components of the International Society for Pharmacoeconomics and Outcomes Research (ISPOR) Principles of Good Practice (Wild et al., 2005). We translated this original English scale using the forward-backward translation methods. First, two independent researchers specializing in dementia care and rehabilitation translated the scale into Japanese. Subsequently, the two translations were combined in a joint meeting with another researcher on public health; different translations were merged through discussion. The prepared Japanese translation was back-translated by a third person whose native language was English, and any part that differed from the original version were re-translated from a forward translation. Furthermore, the back-translation was reviewed by the original authors to finalize the Japanese version. Whereas formal cognitive debriefing with members of the target population was not conducted as a research procedure, informal internal wording checks were conducted by a small number of individuals to identify obvious wording problems to prepare for the Japanese version. Finally, the Japanese version was reviewed in an expert discussion, including researchers on public health, dementia care, rehabilitation, and social work, to assess conceptual equivalence, linguistic clarity, and cultural appropriateness. The finalized DePSS-J Japanese text is shown in Appendix 1.

### Phillipson Dementia Stigma Scale

We used a short form of the PDSA-J (PDSA-J12) as a comparator measure of dementia-related public stigma (Noguchi et al., 2023). The PDSA-J12 consists of 12 items regarding beliefs and attitudes toward dementia, including avoidance, fear, and person-centeredness, with a 5-point Likert scale (1 = “strongly disagree” to 5 = “strongly agree”). The total score ranges from 12 to 60, with higher scores indicating more stigmatized toward dementia. The reliability and validity have been previously verified (Noguchi et al., 2023).

### Subjective well-being

Subjective well-being was assessed using the Japanese version of the World Health Organization Five Well-Being Index (WHO-5) (Awata et al., 2007). It consists of five items on daily positive mental well-being and has a score range from 0 to 25, with higher scores indicating greater subjective well-being.

### Psychological distress

Psychological distress was assessed using the Japanese version of the Kessler 6 scale (K6), which consists of six items on depressed mood and anxiety (Furukawa et al., 2008). A possible score ranges from 0 to 24, with higher scores indicating more psychological distress.

### Sociodemographic information

We collected information on age, gender, marital status, educational attainment, subjective economic status, employment status, and experience of caregiving for a family member living with dementia.

### Statistical analysis

The evaluation of the measurement of the DePSS-J was guided by the relevant COnsensus-based Standards for the selection of health Measurement INstruments (COSMIN) recommendations (Mokkink et al., 2024; Terwee et al., 2018). First, the response distributions for the 16 items of the DePSS-J were calculated. Second, confirmatory factor analysis (CFA) tested model fit. We examined whether the five-factor structure aligned with the original version. Global model fit was evaluated using the Comparative Fit Index (CFI), Tucker-Lewis Index (TLI), Root Mean Square Error of Approximation (RMSEA) with 90% confidence intervals (CIs), and Standardized Root Mean Square Residual (SRMR); good fit (and acceptable fit) criteria were according to a previous report: CFI and TLI ≥ 0.95 (0.90), RMSEA < 0.05 (0.08), and SRMR < 0.05 (0.08) (Brown, 2015). Third, Cronbach’s alpha and McDonald’s omega were calculated to assess internal consistency, while the Spearman-Brown coefficient was calculated for two-item factors (Burden and Exclusion domains). Fourth, to evaluate construct validity, we conducted correlation analyses between each DePSS-J subscale and dementia-related stigma assessed by PDSA-J12, subjective well-being, and psychological distress. We hypothesized that DePSS-J would be positively correlated with the PDSA-J12, indicating the convergent validity, and that the DePSS-J would be negatively and weakly correlated with subjective well-being, while it would be positively and weakly correlated with psychological distress, indicating the discriminative validity. Finally, to assess test-retest reliability, we calculated intraclass correlation coefficients (ICCs) for subscale and overall scores across two time points.

The significance level was set at < 0.05. All statistical analyses were performed using R version 4.5.2 for Windows (R Foundation for Statistical Computing, Austria).

## Results

Data from 319 individuals were analyzed. Participants’ characteristics are shown in Appendix 2. The mean age was 76.3 years (standard deviation [SD] = 7.7; range from 48 to 95). Women accounted for 80.3%. Among the participants, 29.9% had experiences of caregiving for a family member living with dementia.

Table 1 presents the response distributions to the DePSS-J items. The inter-item correlation matrix is shown in Appendix 3. All items were approximately normally distributed, and the mean scores ranged from 2.7 to 4.7, with no clear ceiling or floor effects. In the Fear and discomfort domain, 17.2 to 20.1% of respondents endorsed items 1 to 3 in the direction of greater stigma, compared with 6.9% for item 4. In the Incapability and loss domain, endorsement in the direction of greater stigma was highest for item 6 (53.0%) and ranged from 16.0 to 28.5% for the remaining items. The corresponding proportions ranged from 8.2 to 15.0% for the Acknowledgment of personhood domain. Within the Burden domain, respondents more often endorsed the statement about burden on the family (item 13, 62.7%) than the statement about burden on the healthcare system (item 14, 21.9%). For the Exclusion domain, the proportions were 10.7% for item 15 and 5.3% for item16.

**Table 1.** Endorsement ratings of the DePSS-J.

| No. | Item wording | Mean (SD) | Endorsement of each response option, n (%) |  |  |  |  |  |  |
|  |  |  | 1 | 2 | 3 | 4 | 5 | 6 | 7 |
|  |  |  | Strongly disagree | Disagree | Moderately disagree | Neither agree nor disagree | Moderately agree | Agree | Strongly Agree |
|---|---|---|---|---|---|---|---|---|---|
| **Fear and discomfort** |  |  |  |  |  |  |  |  |  |
| 1 | I feel confident around people with dementia* | 3.7 (1.3) | 8 ( 2.5) | 25 ( 7.8) | 22 ( 6.9) | 144 (45.1) | 60 (18.8) | 52 (16.3) | 8 ( 2.5) |
| 2 | I am comfortable touching people with dementia* | 3.6 (1.3) | 10 ( 3.1) | 17 ( 5.3) | 31 ( 9.7) | 118 (37.0) | 73 (22.9) | 59 (18.5) | 11 ( 3.4) |
| 3 | I feel relaxed around people with dementia* | 3.7 (1.3) | 9 ( 2.8) | 18 ( 5.6) | 37 (11.6) | 124 (38.9) | 71 (22.3) | 50 (15.7) | 10 ( 3.1) |
| 4 | I am afraid of people with dementia | 2.9 (1.2) | 35 (11.0) | 111 (34.8) | 48 (15.0) | 103 (32.3) | 16 ( 5.0) | 5 ( 1.6) | 1 ( 0.3) |
| **Incapability and loss** |  |  |  |  |  |  |  |  |  |
| 5 | People with dementia should always be supervised | 3.3 (1.3) | 26 ( 8.2) | 85 (26.6) | 45 (14.1) | 112 (35.1) | 36 (11.3) | 15 ( 4.7) | 0 ( 0.0) |
| 6 | People with dementia are unpredictable | 4.5 (1.2) | 2 ( 0.6) | 26 ( 8.2) | 20 ( 6.3) | 102 (32.0) | 115 (36.1) | 50 (15.7) | 4 ( 1.3) |
| 7 | People with dementia are very much like children | 3.8 (1.3) | 9 ( 2.8) | 63 (19.7) | 33 (10.3) | 123 (38.6) | 68 (21.3) | 21 ( 6.6) | 2 ( 0.6) |
| 8 | People with dementia are incapable of making any personal decisions | 3.5 (1.3) | 12 ( 3.8) | 79 (24.8) | 56 (17.6) | 111 (34.8) | 46 (14.4) | 14 ( 4.4) | 1 ( 0.3) |
| 9 | People with dementia are no longer themselves because they have dementia | 3.5 (1.3) | 15 ( 4.7) | 83 (26.0) | 44 (13.8) | 103 (32.3) | 55 (17.2) | 18 ( 5.6) | 1 ( 0.3) |
| **Acknowledgment of personhood** |  |  |  |  |  |  |  |  |  |
| 10 | People with dementia can enjoy life* | 3.5 (1.2) | 4 ( 1.3) | 20 ( 6.3) | 24 ( 7.5) | 118 (37.0) | 85 (26.6) | 62 (19.4) | 6 ( 1.9) |
| 11 | People with dementia can feel when others are kind to them* | 3.3 (1.1) | 3 ( 0.9) | 13 ( 4.1) | 10 ( 3.1) | 107 (33.5) | 98 (30.7) | 80 (25.1) | 8 ( 2.5) |
| 12 | It is possible to enjoy interacting with people with dementia* | 3.3 (1.2) | 8 ( 2.5) | 12 ( 3.8) | 10 ( 3.1) | 106 (33.2) | 101 (31.7) | 73 (22.9) | 9 ( 2.8) |
| **Burden** |  |  |  |  |  |  |  |  |  |
| 13 | People with dementia are a burden to their family | 4.7 (1.1) | 3 ( 0.9) | 15 ( 4.7) | 14 ( 4.4) | 87 (27.3) | 139 (43.6) | 52 (16.3) | 9 ( 2.8) |
| 14 | People with dementia are a burden on the healthcare system | 3.6 (1.3) | 20 ( 6.3) | 59 (18.5) | 34 (10.7) | 136 (42.6) | 53 (16.6) | 15 ( 4.7) | 2 ( 0.6) |
| **Exclusion** |  |  |  |  |  |  |  |  |  |
| 15 | I would exclude people with dementia from activities | 3.1 (1.2) | 33 (10.3) | 88 (27.6) | 53 (16.6) | 111 (34.8) | 28 ( 8.8) | 6 ( 1.9) | 0 ( 0.0) |
| 16 | I would ignore people with dementia | 2.7 (1.2) | 46 (14.4) | 125 (39.2) | 55 (17.2) | 76 (23.8) | 11 ( 3.4) | 6 ( 1.9) | 0 ( 0.0) |

\*Reversed items.
DePSS-J, Japanese version of the Dementia Public Stigma Scale. SD, standard deviation.

Figure 1 illustrates the CFA of the DePSS-J. The five-factor structure model, presented in its original version, showed marginal to acceptable fit: chi-square = 297.32 (df = 94, *P* < 0.001); CFI = 0.891; TLI = 0.861; RMSEA = 0.082 (90% CI = 0.072 to 0.093); SRMR = 0.074. Although the SRMR indicated an acceptable fit, the CFI and TLI were below commonly used thresholds, and the RMSEA indicated a borderline fit. All items loaded significantly on their hypothesized factors, with factor loadings ranging from 0.410 to 0.955. Most items showed moderate to strong loadings on their respective factors, although FD4 (0.433) and B13 (0.410) had relatively lower loadings.

**Figure 1.**
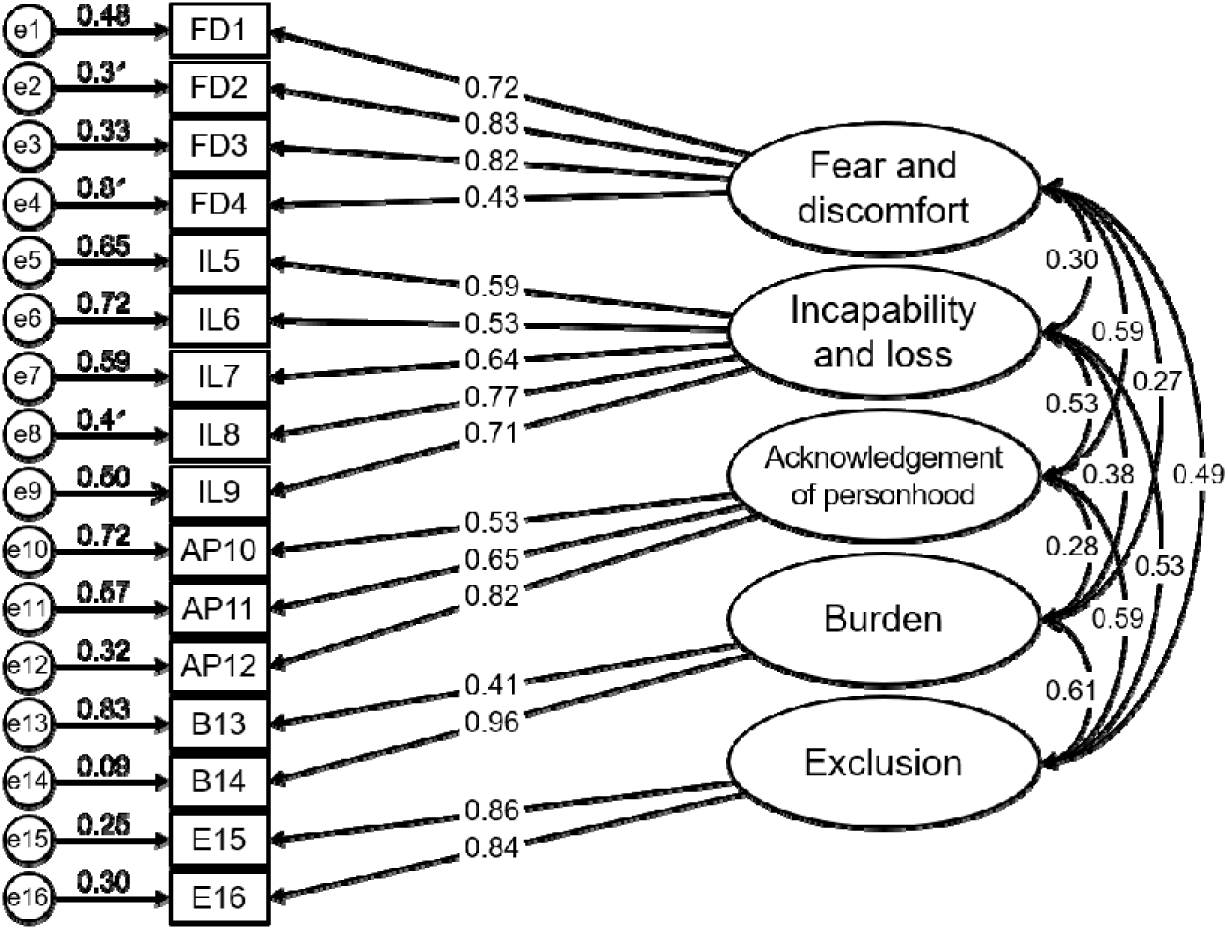
Confirmatory factor analytical model of the Japanese version of the Dementia Public Stigma Scale (DePSS-J), using maximum likelihood estimates. Numbers on the lines between factors indicate covariance between factors, and numbers on arrows from factors to scale items indicate standardized factor loading estimates. Chi-squared = 297.32 (df = 94, *P* < 0.001); comparative fit index (CFI) = 0.891; Tucker–Lewis index (TLI) = 0.861; root mean square error of approximation (RMSER) = 0.082 (90% confidence interval = 0.072 to 0.093); standardized root mean square residual (SRMR) = 0.074.

Table 2 shows the correlations between the DePSS-J subscales. Correlations ranged from 0.149 to 0.494, with overall weak to moderate positive associations. The strongest correlation was observed between the domains of Fear and discomfort and Exclusion (factors 1 and 5: r = 0.494), followed by Fear and discomfort and Acknowledgment of personhood (factors 1 and 3: r = 0.460) and Burden and Exclusion (factors 4 and 5: r = 0.453).

**Table 2.** Correlations between the DePSS-J subscales.

|  | Correlation coefficients |  |  |  |  |
|  | Fear and discomfort | Incapability and loss | Acknowledgment of personhood | Burden | Exclusion |
|---|---|---|---|---|---|
| Factor 1: Fear and discomfort | 1.000 |  |  |  |  |
| Factor 2: Incapability and loss | 0.275*** | 1.000 |  |  |  |
| Factor 3: Acknowledgment of personhood | 0.460*** | 0.390*** | 1.000 |  |  |
| Factor 4: Burden | 0.230*** | 0.361*** | 0.149** | 1.000 |  |
| Factor 5: Exclusion | 0.494*** | 0.423*** | 0.423*** | 0.453*** | 1.000 |

Pearson correlation significant: \*\*, *P* < 0.01; \*\*\*, *P* < 0.001.
DePSS-J, Japanese version of the Dementia Public Stigma Scale.

Appendix 4 shows the internal consistency of the scale. Each factor indicated moderate to high internal consistency, except for factor 4 (Cronbach’s alpha = 0.72 to 0.78 and McDonald’s omega = 0.72 to 0.80 for factors 1 to 3; Spearman-Brown = 0.84 for factor 5). However, factor 4 (Burden) suggested low internal consistency (Spearman-Brown = 0.56). The overall score, which is drawn by adding all 16 items together, showed high internal consistency (Cronbach’s alpha = 0.86 and McDonald’s omega = 0.86).

Table 3 presents correlations between the DePSS-J and external criterion variables. Each of the DePSS subscales and the total score showed a generally moderate and positive correlation with public stigma as measured by the PDSA-J12 (Fear and discomfort, r = 0.436; Incapability and loss, r = 0.314; Acknowledgment of personhood, r = 0.409; Burden, r = 0.372; Exclusion, r = 0.489; DePSS-J total, r = 0.554). Conversely, the DePSS-J exhibited weak or little negative correlations with subjective well-being (r = -0.181 to -0.050) and weak or little positive correlations with psychological distress (r = 0.102 to 0.181).

**Table 3.** Correlations between the DePSS-J and external criterion variables.

|  | Public stigma assessed by the PDSA-J12 | Subjective well-being | Psychological distress |
|---|---|---|---|
| Factor 1: Fear and discomfort | 0.436*** | -0.178** | 0.154** |
| Factor 2: Incapability and loss | 0.314*** | -0.050 | 0.123* |
| Factor 3: Acknowledgment of personhood | 0.409*** | -0.130* | 0.102 |
| Factor 4: Burden | 0.372*** | -0.120* | 0.113* |
| Factor 5: Exclusion | 0.489*** | -0.181** | 0.145* |
| DePSS-J total | 0.554*** | -0.174** | 0.181** |

Pearson correlation significant: \*, *P* < 0.05; \*\*, *P* < 0.01; \*\*\*, *P* < 0.001.
DePSS-J, Japanese version of the Dementia Public Stigma Scale; PDSA-J12, Japanese version of the Phillipson Dementia Stigma Assessment Scale 12 items.

Table 4 indicates the test-retest scores between two time points. The ICCs for the DePSS-J subscales ranged from 0.55 to 0.71, while the ICC for the overall was 0.79.

**Table 4.** Scores of the DePSS-J on two occasions (n = 70)

|  | Score range | First administration |  | Second administration |  | ICC (95% CI) | *P*-value |
|  |  | Mean (SD) | Observed range | Mean (SD) | Observed range |  |  |
|---|---|---|---|---|---|---|---|
| Factor 1: Fear and discomfort | 4–28 | 13.6 (4.1) | 4–21 | 13.3 (3.8) | 5–23 | 0.61 (0.44–0.74) | < 0.001 |
| Factor 2: Incapability and loss | 5–35 | 18.8 (4.7) | 9–29 | 18.4 (5.0) | 7–31 | 0.71 (0.57–0.81) | < 0.001 |
| Factor 3: Acknowledgment of personhood | 3–21 | 10.4 (2.9) | 5–19 | 9.2 (2.7) | 5–18 | 0.57 (0.32–0.73) | < 0.001 |
| Factor 4: Burden | 2–14 | 8.0 (1.8) | 2–12 | 8.3 (1.8) | 2–13 | 0.55 (0.36–0.69) | < 0.001 |
| Factor 5: Exclusion | 2–14 | 5.8 (2.3) | 2–10 | 5.8 (2.1) | 2–12 | 0.63 (0.46–0.75) | < 0.001 |
| DePSS-J total | 16–112 | 56.6 (11.8) | 27–85 | 54.9 (12.0) | 26–92 | 0.79 (0.69–0.87) | < 0.001 |

CI, confidence interval; DePSS-J, Japanese version of the Dementia Public Stigma Scale; ICC, intraclass correlation coefficient; SD, standard deviation.

## Discussion

This study developed the Japanese form of the DePSS, an instrument evaluating public stigma toward dementia. The DePSS-J indicated marginal to acceptable factorial validity, moderate to high internal consistency, good construct validity, and moderate to good test-retest reliability. Establishing this scale based on an attribution theory would help in understanding people’s stigmatization toward dementia in Japan, thereby supporting the overcoming of dementia-related stigma.

The subscale correlations suggest that respondents who endorsed more negative beliefs about the abilities, personhood, or perceived burden of people living with dementia tended to report greater fear and discomfort, and both these beliefs and feelings were associated with stronger intentions to exclude. This pattern leads to partial support to the links among cognitive attributions, emotional responses, and behavioral intentions proposed attribution theory (Corrigan, 2000; Sheehan et al., 2022). The DePSS-J allows these aspects of dementia-related public stigma to be separately examined and understood in Japanese society.

The model fit of the five-factor structure was somewhat mixed, suggesting that the factor structure shown in the original version was not fully reproduced in this sample. Although most items showed appropriate factor loadings, items 4 and 13 had relatively low loadings (0.43 and 0.41, respectively). In the Fear and discomfort domain, item 4 assesses explicit fear toward people living with dementia, whereas the other items consisted of reversed items related to confidence, comfort, and relaxation when interacting with them. These items, representing the emotional aspects of stigma, may capture somewhat different responses, while differences in their wording may also have contributed. In the Burden domain, item 13 concerns burden on families, whereas item 14 relates to burden on the healthcare system. Perception of family burden may partly reflect recognition of caregiving demands, potentially explaining the weaker associations between these items. Especially in East Asia, where family ties such as a sense of filial duty are emphasized (Tsutsui et al., 2014; Wang et al., 2023), the emotional response to family burden may be stronger. This partly accounts for the inadequacy of internal consistency in this domain. Nevertheless, because the factor loadings of these items were not extremely low, we retained the original item grouping and scoring to maintain consistency with the original instrument. Further research is required to clarify the interpretation of these items and to assess the stability of the factor structure.

As hypothesized the DePSS-J total and subscales correlated positively with the dementia-related public stigma assessed by the PDSA-J12, suggesting the convergent validity. Previous research of the Korean version examined associations with dementia-related attitudes and fear, although other language versions have not been sufficiently tested for concurrent validity (Choi & Jeongsoo, 2025; Kim et al., 2022; Kolmans et al., 2026; Lu et al., 2026; Sturaro et al., 2025). The present study extends these works by directly comparing the DePSS-J with an established measure of public stigma. Meanwhile, the DePSS-J showed weaker correlations with psychological health, as expected for measures of conceptually distinct constructs; this suggests that it may be less dependent on levels of mental health or psychological distress. These support the plausibility of the DePSS-J measures.

This study has several limitations. First, this study participants were limited to middle-aged and older adults. The suitability of the Japanese version in younger populations requires further investigations based on broader age group samples. Second, although the translation underwent expert review, the comprehensibility of the Japanese items was not formally assessed through cognitive debriefing with members of the target population. The comprehensibility and cultural appropriateness of the translated items may not have been fully evaluated from the perspective of the intended respondents. Additional research incorporating cognitive debriefing is warranted to further confirm the content validity and cultural appropriateness. Third, this study was based on a convenience sample in one area of Japan, limiting the generalizability of the findings. Future studies based on representative samples are needed.

## Conclusion

This study developed the DePSS-J, a theory-based measure of dementia-related public stigma, and evaluated it in Japanese society. The findings supported the convergent validity and test-retest reliability, although model fit showed marginal to acceptable. The instrument, incorporating multiple dimensions of stereotypes, prejudices, and discrimination in stigmatizing aspects, may help deepen understanding of dementia-related stigma and inform efforts to reduce it in Japan.

## Acknowledgements

We wish to express our sincere gratitude to Dr. Sarang Kim, Australian Institute of Health and Welfare, for the contribution to the study. We appreciate Rieko Kato and the staff of Ai-Ai Mind Inc. for their contribution to this study. We also thank Crimson Interactive Pvt. Ltd. (Ulatus; www.ulatus.jp) for the assistance in manuscript translation and editing.

## Author contributions

TN conceptualized and designed the study, participated in data collection, analyzed the data, and drafted and revised the manuscript. YK, KY, and TH supported designing the study and revised and critically revised the manuscript. ES was involved in the data collection and reviewed and critically revised the manuscript.

## Data availability statement

The data that support the findings of this study are available on request from the corresponding author. The data is not publicly available due to privacy or ethical restrictions.

