## Appendix 1-4 for "Development of a Japanese version of the Dementia Public Stigma Scale (DePSS-J)"

**Appendix 1. Japanese survey form of the Dementia Public Stigma Scale (DePSS-J)**

**認知症についてあなたが感じていることに、あてはまる番号を１つ選んでください。**

|  | 全くそう思わない | そう思わない | ややそう思わない | どちらともいえない | ややそう思う | そう思う | 非常にそう思う |
| --- | --- | --- | --- | --- | --- | --- | --- |
| **１ 私は認知症の人のそばにいるとき、自信を持って 接することができる*** | **１** | **２** | **３** | **４** | **５** | **６** | **７** |
| **２ 私は認知症の人に触れることに抵抗がない*** | **１** | **２** | **３** | **４** | **５** | **６** | **７** |
| **３ 私は認知症の人のそばにいるとき、落ち着いていられる*** | **１** | **２** | **３** | **４** | **５** | **６** | **７** |
| **４ 私は認知症の人を怖いと感じる** | **１** | **２** | **３** | **４** | **５** | **６** | **７** |
| **５ 認知症の人は常に監視されるべきだ** | **１** | **２** | **３** | **４** | **５** | **６** | **７** |
| **６ 認知症の人の行動は予測できない** | **１** | **２** | **３** | **４** | **５** | **６** | **７** |
| **７ 認知症の人はまるで子どものようだ** | **１** | **２** | **３** | **４** | **５** | **６** | **７** |
| **８ 認知症の人は、自分のことを何も決めることができない** | **１** | **２** | **３** | **４** | **５** | **６** | **７** |
| **９ 認知症の人は、認知症になったことで、 もはやその人らしさを失っている** | **１** | **２** | **３** | **４** | **５** | **６** | **７** |
| **10 認知症の人は人生を楽しむことができる*** | **１** | **２** | **３** | **４** | **５** | **６** | **７** |
| **11 認知症の人は、他人が自分に親切にしてくれることを 感じ取ることができる*** | **１** | **２** | **３** | **４** | **５** | **６** | **７** |
| **12 認知症の人との交流を楽しむことは可能である*** | **１** | **２** | **３** | **４** | **５** | **６** | **７** |
| **13 認知症の人は家族にとって負担である** | **１** | **２** | **３** | **４** | **５** | **６** | **７** |
| **14 認知症の人は医療制度にとって負担である** | **１** | **２** | **３** | **４** | **５** | **６** | **７** |
| **15 私は認知症の人を活動から除外するだろう** | **１** | **２** | **３** | **４** | **５** | **６** | **７** |
| **16 私は認知症の人を無視するだろう** | **１** | **２** | **３** | **４** | **５** | **６** | **７** |

*逆転. Fear and discomfort (恐怖と不快感：1-4), Incapability and loss (能力と自律性の否定：5-9), Acknowledgement of personhood (その人らしさの承認：10-12), Burden (負担視：13, 14), Exclusion (排除：15, 16)

**Appendix 2. The characteristics of the study participants**

|  |  | Overall |
| --- | --- | --- |
|  |  | n = 319 |
| Age (years), mean (SD) |  | 76.3 (7.7); range 48 to 95 |
| Gender, n (%) | Men | 63 (19.7) |
|  | Women | 256 (80.3) |
| Marital status, n (%) | Married | 220 (69.0) |
|  | Separated | 75 (23.5) |
|  | Divorced | 15 ( 4.7) |
|  | Never married | 8 ( 2.5) |
|  | Others | 1 ( 0.3) |
| Educational attainment (years), n (%) | < 10 | 23 ( 7.3) |
|  | 10 to 12 | 145 (46.0) |
|  | ≥ 13 | 147 (46.7) |
| Subjective economic status, n (%) | Afford | 40 (12.7) |
|  | Somewhat afford | 81 (25.6) |
|  | Middle | 174 (55.1) |
|  | Somewhat severe | 19 ( 6.0) |
|  | Severe | 2 ( 0.6) |
| Working status, n (%) | Working | 56 (17.7) |
|  | Retired | 223 (70.6) |
|  | Never working | 37 (11.7) |
| Experience of caregiving for a family member living with dementia, n (%) | No | 209 (70.1) |
|  | Yes | 89 (29.9) |

SD, standard deviation.

Missing data: n = 4 for educational attainment; n = 3 for subjective economic status; n = 3 for working status; n = 21 for experience of caregiving for a family member living with dementia.

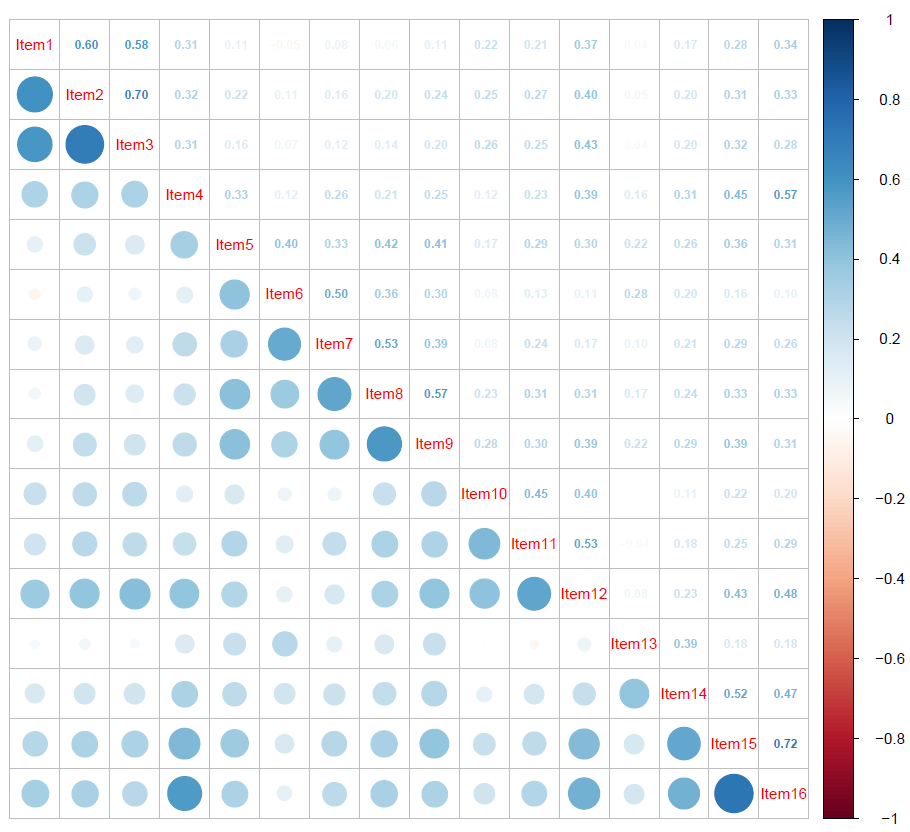

**Appendix 3. Correlation matrix of the Japanese version of the Dementia Public Stigma Scale (DePSS-J).** Circles in the lower triangle and numeric values in the upper triangle represent Pearson correlation coefficients between all items. Circle size and color intensity indicate the magnitude of correlations (blue = positive, red = negative). Diagonal elements are omitted.

**Appendix 4. Internal consistency of the DePSS-J**

|  | No. of items | Cronbach's α | McDonald's ω | Inter-item r | Spearman–Brown |
| --- | --- | --- | --- | --- | --- |
| Factor 1: Fear and discomfort | 4 | 0.78 | 0.80 | — | — |
| Factor 2: Incapability and loss | 5 | 0.78 | 0.79 | — | — |
| Factor 3: Acknowledgment of personhood | 3 | 0.72 | 0.72 | — | — |
| Factor 4: Burden | 2 | — | — | 0.39 | 0.56 |
| Factor 5: Exclusion | 2 | — | — | 0.72 | 0.84 |
| DePSS-J total | 16 | 0.86 | 0.86 | — | — |

DePSS-J, Japanese version of the Dementia Public Stigma Scale
